# Streamlining Assessment of Variant Eligibility for Antisense Oligonucleotide Therapy – introducing AVEC and N1C VARIANT 2.0

**DOI:** 10.64898/2026.12.04.26368298

**Authors:** Emil Schober, David Cheerie, Logan Newton, Emma Sherrill, Aubrie Soucy Verran, Bushra Haque, Keri Callegari, Dianne Laboy Cintron, Nour Elkhateeb, Charu Kaiwar, Jangsup Moon, Hui Jin Shin, Nicole S.Y. Liang, Eloise S. Beer Wells, Ella F. Whittle, Lukas Dunkl, Jonathan Kölschbach, Sarah Kreuz, Peter Lautermann, Reagan HC Lee, Hellen Lesmann, Reza Maroofian, Viktor Schober, Charlotte Schöner, Sonja Wegscheider, Lisa Werr, Lia Boyle, Danique Beijer, Alissa M. D’Gama, Matthis Synofzik, Haiyan Zhou, Margot A. Cousin, Gregory Costain, Hormos S. Dafsari, Marlen Lauffer, the N=1 Collaborative

## Abstract

Even though effective therapies are still lacking for around 95% of rare conditions, improved genetic diagnoses, together with progress in molecular biotechnology, have led to a sharp increase in the development of genetic therapies in recent years. Notably, over 60 individualized genetic therapies have been developed since 2018 and delivered to approximately 100 individuals globally. Yet, not all pathogenic variants are equally suitable for therapeutic development, and careful evaluation of possible targets is key to therapeutic success. The N=1 Collaborative previously established variant eligibility guidelines for antisense oligonucleotides (ASOs)(N1C VARIANT Guidelines). Drawing on our experience from applying these guidelines across multiple cohorts, we present an updated version, VARIANT 2.0, which includes new sections and expanded guidance for previously published sections. Since manual assessment of variants is time-consuming and often error-prone, we also introduce the Advanced Variant Eligibility Calculator (AVEC), a semi-automated tool that aids in variant eligibility assessment. AVEC provides variant eligibility assessment for different ASO modalities using the v2.0 guidelines. The tool was tested by a group of experienced and inexperienced assessors. We further applied the tool to a manually assessed cohort of 152 variants, with the tool showing a concordance of 67.9% initially, which increased to 98.6% when applying the “override” function of the tool.

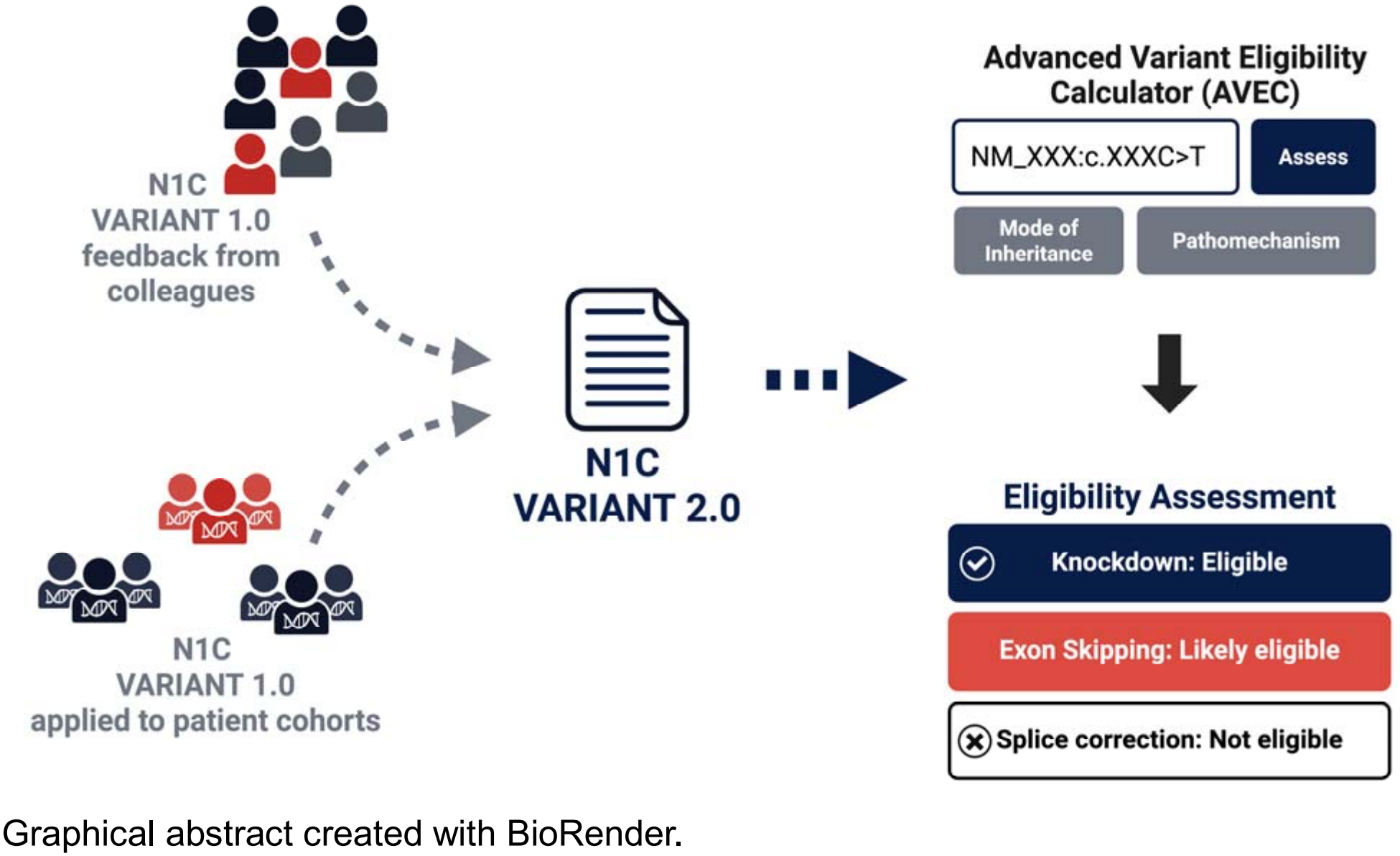
Graphical abstract. Graphical abstract created with BioRender.

## Introduction

Rare diseases affect more than 300 million people worldwide.^1,2^ While 80% of the approximately 8,000 rare disorders are thought to be genetic in origin, only about 5% have a targeted genetic therapy available.^3^ Importantly, almost 70% of rare diseases manifest in childhood,^4^ and 30% of children affected by a rare disease die before turning five.^4^

Recent advances have expanded the pre-clinical and clinical development of genetic therapies for rare diseases, including for individuals with unique, disease-causing variants.^5–8^ These targeted therapies include RNA-based therapies (such as antisense oligonucleotides (ASOs) and siRNA), gene editing, and gene replacement approaches. To date, around 100 patients have been treated with a customized genetic therapy, with ASOs currently being the main therapeutic modality.^9–17^ ASOs are short chains of modified synthetic nucleic acids that can modulate RNA transcripts in various ways. ASOs can be utilized to either downregulate mutant transcripts in the presence of gain-of-function and dominant-negative variants, or modulate splicing (either by correcting aberrant splicing, inducing exon skipping, or exon inclusion to correct reading frames). Additionally, ASOs can be used for transcript upregulation from the wildtype allele in the case of haploinsufficiency.^18^ To understand which pathogenic DNA variants are most suitable for ASO therapy development, the N=1 Collaborative (N1C, n1collaborative.org, a global initiative aimed at streamlining N=1 therapy developments) has previously published a standardized framework to assess variants for their ASO therapeutic eligibility – the N1C VARIANT guidelines.^19^ These guidelines have since been successfully applied to multiple rare disease patient cohorts, demonstrating their usability and value in assessing variants for eligibility for ASO therapy.^20,21^ Yet, not all variants could readily be assessed with the first version of the guidelines. In response, the Patient Identification Working Group (PIWG) of the N1C refined and expanded its guidelines, allowing for more elaborate variant assessments.^22^ Based on the feedback and reported experiences using the guidelines since their initial release in autumn 2024, several sections were further refined and/or updated to enhance clarity, provide new resources, reflect advances in the field, or address exceptions and complex scenarios encountered in practice.

One major bottleneck for variant assessment is the manual data collection, which requires familiarity with using a variety of genetic databases and resources. This is not only time-consuming, but also highly susceptible to user variation. Automation of the assessment procedure, including the necessary provision of relevant information, has the potential to increase throughput and consistency in identifying patients and variants for ASO development. Here, we present the Advanced Variant Eligibility Calculator (AVEC), an application that semi-automatically assesses pathogenic variants for ASO eligibility for splice correction, exon skipping, transcript knockdown, and potential wildtype-upregulation strategies. We piloted AVEC using a group of trained and untrained assessors and determined the tool’s accuracy using a previously manually assessed patient cohort,^21^ highlighting its efficiency in assisting with variant assessments.

## Methods

### N1C VARIANT 2.0 Guideline development

#### Drafting of version 2.0

The N1C PIWG ASO Guideline Task Force reviewed version 1.0 of the N1C VARIANT guidelines to identify areas requiring clarification, expanded guidance, or new sections.^19^ Members provided written feedback informed by their experience applying the guidelines, supplemented by feedback from colleagues who applied and implemented the guidelines in their institutions. A writing group incorporated the proposed revisions and discussed them over two rounds of feedback and revision. The penultimate draft was circulated to all task force members and relevant stakeholders for a final round of minor feedback (e.g., grammar and clarity). All comments were collected in writing and incorporated into the final version. The N1C VARIANT 2.0 guideline is available in the supplement (supplementary file S1).

#### Update of additional information

In parallel with drafting version 2.0, we reviewed the example assessments and prepared new examples related to the new sections for version 2.0. To aid in the assessment of variants toward eligibility for upregulation from the wildtype, a new combined file containing curated data from relevant publications was generated (Supplementary file S2). Data from Mittal et al., Lim et al., Felker et al., and Beer Wells et al. on eligible untranslated regions, naturally occurring antisense transcripts, alternative splicing events and poison exons, were extracted from the corresponding supplemental files.^23–27^ The data from all available genes from each paper were combined into one spreadsheet file. For each gene in the combined file, gene constraint and dosage sensitivity metrics were annotated, including pLI, ClinGen HI, ClinGen TS, pHaplo, and pTriplo scores. The pLI score was downloaded from gnomAD v.4.0 (https://gnomad.broadinstitute.org/downloads). ClinGen HI and TS scores were downloaded from ClinGen (https://search.clinicalgenome.org/kb/downloads). The pHaplo and pTriplo dosage sensitivity scores^28^ were downloaded from the UCSC Table Browser as BigBed files and processed for annotation. The annotations extracted from Beer Wells et al. included candidate skippable 5′UTR uORF-containing exons in haploinsufficient disease genes, including features used to prioritize exon skipping targets.^27^ If a gene contained more than one candidate exon, values were comma-separated. Additionally, genes in the combined file were annotated with the names of their corresponding antisense transcripts using the HGNC database (https://www.genenames.org/). Antisense long non-coding RNAs were identified based on the presence of the terms “antisense” or “regulatory RNA” in the “name,” “alias_name,” or “prev_name” fields, and annotated matches were included in the “HUGO antisense” column.

### AVEC development

We developed AVEC using Python 3.11.9 and the Flask framework. AVEC follows the logic outlined in the updated v2.0 VARIANT guidelines (supplementary file S1). AVEC draws upon ClinGen to derive the mode of inheritance (accessed 21.09.2026).^29^ Additionally, AVEC provides a query summary with Information regarding the input variant, the option to change to the MANE Select transcript (if it is not already the input transcript), a link to the Ensembl page of the transcript,^30^ the predicted protein consequence, if available, a link to the respective Orpha.net page,^31^ Clingen Haploinsufficency and Triplosensitivity scores (accessed 10.05.2026), the predicted pHaplo and pTriplo scores,^28^ and a visualization of the variant in respect to the transcript and protein domains using the Integrative Genomics Viewer (IGV).^32^ The user needs to input the pathomechanism of the variant for pathomechanism-dependent assessment manually. All exonic variants are assessed for exon skipping by default independent of pathomechanism and inheritance pattern. Additionally, gain-of-function and dominant-negative variants are assessed for knockdown. Monoallelic loss-of-function variants are assessed for wildtype-upregulation. Intronic variants indicated as impacting splicing are solely assessed for splice correction unless additional pathomechanism information is provided.

All input variants are compared to the N1C Gene Registry (https://generegistry.n1collaborative.org/) to identify existing therapies and already assessed variants. The N1C Gene Registry is a publicly available resource providing information on available marketed genetic therapies, available N=1 therapies, therapies under development, and variants previously assessed for ASO eligibility.^33^

The code underlying AVEC is openly available under a GNU-AGPL v3 license (https://github.com/emilschober/AVEC). AVEC can be accessed for free via avec.uni-koeln.de.

#### Literature search

AVEC queries PubMed with automated search terms that will be modified dependent on the input variant (supplementary file S3).^34^ The relevant publication titles are shown on the website in the respective sections within the literature search section. AVEC also queries Varaico: Literature-Extracted Genetic Variants (https://varaico.com), a webtool that automatically extracts variants from literature and delivers search results specific for individual variants,^35^ and LitVar2 (https://www.ncbi.nlm.nih.gov/research/litvar2/), a similar variant-extraction system.^36^

#### Splice correction assessment

For splice correction, the variant is compared to SpliceVarDB and SSCVDB – both are databases of splice-altering variants.^37,38^ Only RNA-seq and qPCR methods are accepted as experimental validation of splice altering effects. If no evidence is found, the user can manually input that splice-altering effects have been functionally validated with qPCR or RNA-seq. Otherwise, the variant is categorized as ‘unable to assess’ for splice correction. All variants are assessed based on distance to the canonical splice site as described in the N1C guidelines. Exon inclusion is not currently addressed by AVEC, as it requires detailed manual assessment.

#### Exon skipping assessment

Exonic variants are always assessed for exon skipping, initially for a single exon. If the exon harboring the variant is out of frame, the variant is assessed for double-exon skipping using the adjacent (upstream and downstream) exons. For exon skipping assessments, AVEC relies on the Ensembl REST API with hg38 as the reference genome.^30^ The HGVS variant is processed via the variant effect predictor (VEP) and uses the coordinates to map it to the MANE Select or Ensembl canonical transcript (unless another transcript is provided).^39^ For functional domain annotation, the genomic exon coordinates are compared to the databases CDD, Pfam, SMART, PROSITE profiles, PROSITE patterns SUPERFAMILY, PRINTS, and ProDom.^40–46^ The functional domains are reduced to unique InterPro annotations to avoid multiple annotation of the same domain.^47^

Additionally, AVEC provides tandem repeat data from TrexomeDB (https://trexomedb.rnatherapy.nl/),^37^ to identify tandem repeat domains. Exon length, coding sequence length, and stop codon creation upon skipping is assessed based on the input transcript if a user inputs a transcript, or the MANE Select transcript if the user uses another input (e.g. genomic coordinates). If the input variant is not MANE Select, the tool displays a warning and the option to additionally assess the variant based on the MANE Select transcript is given. Publicly known variants in the relevant region of the exon under evaluation are retrieved through Ensembl VEP.^39,48^ AVEC shows all pathogenic variants within the exon for which at least two or more submitters have provided assertion criteria and their interpretations are in agreement (ClinVar 2-Star review minimum) with a link. The user needs to assess if the criterion for a mutational hotspot applies. Possible evidence for pathogenic effects of exon skipping is gathered through splice donor/acceptor variants categorized as “pathogenic” or “likely pathogenic” on VEP. If pathogenic splice site variants are identified, AVEC indicates these variants, but the criterion is not applied until the user verifies manually that the variants indeed lead to exon skipping and a pathogenic effect. Functional evidence that in-frame deletions are pathogenic is gathered from in-frame deletion variants categorized as “pathogenic” or “likely pathogenic” on VEP with a ClinVar 2-Star review minimum. Variant eligibility towards exon skipping is assessed according to version 2.0 of the N1C VARIANT guidelines (supplementary file S1). Briefly, an exon is classified as “eligible”, “likely eligible”, “unlikely eligible” or “not eligible” based on information regarding the overall length of the exon, exon size relative to coding region, encoded functional domains and overall protein function upon exon skipping, the generation of new codons on the exon-exon junction, and the effect of variants within and surrounding the canonical splice sites of the exon. AVEC also includes a link to the HAWK-EYE web tool, which offers an overview of exons assessed according to the N1C VARIANT guidelines and classified based on their dispensability. AVEC provides users with these dispensability ratings alongside the corresponding ASO sequences designed for dispensable exons.^49^

#### Knockdown assessment

If the variant is specified as gain-of-function or dominant-negative, it is assessed for knockdown strategies. For dominant-negative variants, AVEC warns users that ASO-mediated knockdown may need to be allele-specific to ensure the continued expression of the wildtype allele. If the target gene is also associated with dominantly inherited loss-of-function variants or there is sufficient evidence for haploinsufficiency, the variant is ranked as “unlikely eligible” because knockdown might be harmful. Haploinsufficiency and mode of inheritance are derived from ClinGen. If the gene is known to be haplosufficient, the variant is ranked as “likely eligible”. AVEC further provides users with a link to the HAWK-EYE webtool. AVEC further provides users with a link to the HAWK-EYE web tool. The HAWK-EYE knockdown analysis offers an overview of SNPs derived from the 1000 Genomes Project that can be targeted for allele-specific knockdown, alongside the corresponding ASO sequences designed to target these SNPs.^49,50^

#### Wildtype upregulation assessment

If the variant is a heterozygous loss-of-function variant inherited in an autosomal dominant manner, the variant is assessed for wildtype-upregulation. The assessment is done by looking for upstream open reading frames (uORFs), natural antisense transcripts or poison exons based on curated data (supplementary file S2) updated from our prior work. As this can be considered a basic, initial assessment of potential therapeutic options and requiring further, more in-depths evaluations, variants are categorized as ‘potential possibilities identified’ or ‘no potential possibilities identified’.

#### Overrides

If the user has information necessary for variant assessment not available in the databases underlying AVEC, they are able to modify the initial assessment by accepting or declining specific assessed criteria and ‘commit manual ’overrides’. This will lead to a new assessment using the modified input. Changes to the original assessment will be marked in bold.

#### Saving Reports

AVEC outputs can be saved as a static .html file. All out-links to underlying data and the assessment results are available. Additionally, user input and overrides are indicated, and a comment function gives users the possibility to make remarks for later use. The saved report includes release versions used for the assessment if available and a timestamp when it was created.

#### Data processing

AVEC does not store queries, results, selections, overrides or commentary on the server. AVEC uses publicly available resources and submits variant data to these for assessment (e.g., the entered variant is given to the ENSEMBL REST API). Public reference data acquired from Ensembl, NCBI E-utilities, NCBI LitVar2, TReXome DB, N1C Gene Registry, and HAWK-EYE is cached in server memory to speed up repeated assessments. It is never written to disk and automatically deleted after 24 hours. Reports are generated locally in the user’s browser and never stored on the server.

### Video Tutorials

To support the use of AVEC, we provide a short video tutorial. The video walks users through the features of AVEC using example assessments. The videos were designed and recorded on Microsoft PowerPoint. The videos were conceptualized and developed by two co-authors and reviewed by a team of co-authors. All variants discussed in the video have been manually assessed and published (Gene-STEPS).^21^ Variants were selected to ensure that the video demonstrates multiple features of the tool. The video is available on the N1C YouTube channel: https://youtu.be/wMxbdUAIv9k

### AVEC-testing by Novice and Experienced Assessors

A first version of the AVEC tool was tested by a set of trained as well as novel variant eligibility assessors. The assessors within each group (experienced and novice) were subdivided into two groups each. Each assessor received a set of 10 test variants and was tasked with assessing five variants manually using v2.0 of the VARIANT guidelines and five variants using AVEC. We switched the two test sets around, so that we received assessment outcomes of manual and automated assessment for each variant from each group. We reviewed the assessment outcomes and the feedback we received on the usability of the tool.

### AVEC testing manually assessed cohort

One assessor independently assessed a published cohort of variants that had been evaluated using the N1C VARIANT Guidelines.^51^ The assessor recorded the tool’s default outcome when only variant information was entered, how these outcomes compared with the original manual assessments, the outcome following manual override during data collection, and whether the final assessment aligned with the original evaluation. Summary statistics describing assessment outcomes were calculated using Microsoft Excel. Only variants in scope of assessment by AVEC were assessed (i.e. variants that were not a copy number loss, a copy number duplication, or an unbalanced translocation, as discussed in the N1C VARIANT guidelines). The assessments are available in supplemental file S4.

## Results

### N1C VARIANT version 2.0

The N1C VARIANT Guidelines have been updated following a structured review process implemented by the N1C PIWG as part of the initial guidelines establishment.^19^ Updates were based on feedback we received since the initial release of the guidelines as well as our own experience in the past year.

The changes include the provision of additional information and explanation on exceptions and difficult cases (see Table 1). For example, we provide a more detailed consideration for the exon skipping assessments, including clearer explanation on identification and assessment of functional domains as well as consideration for double– and multi-exon skipping. We also provide more insight into the assessment of wildtype upregulation, including an updated table to be used for the assessment.

**Table 1.**
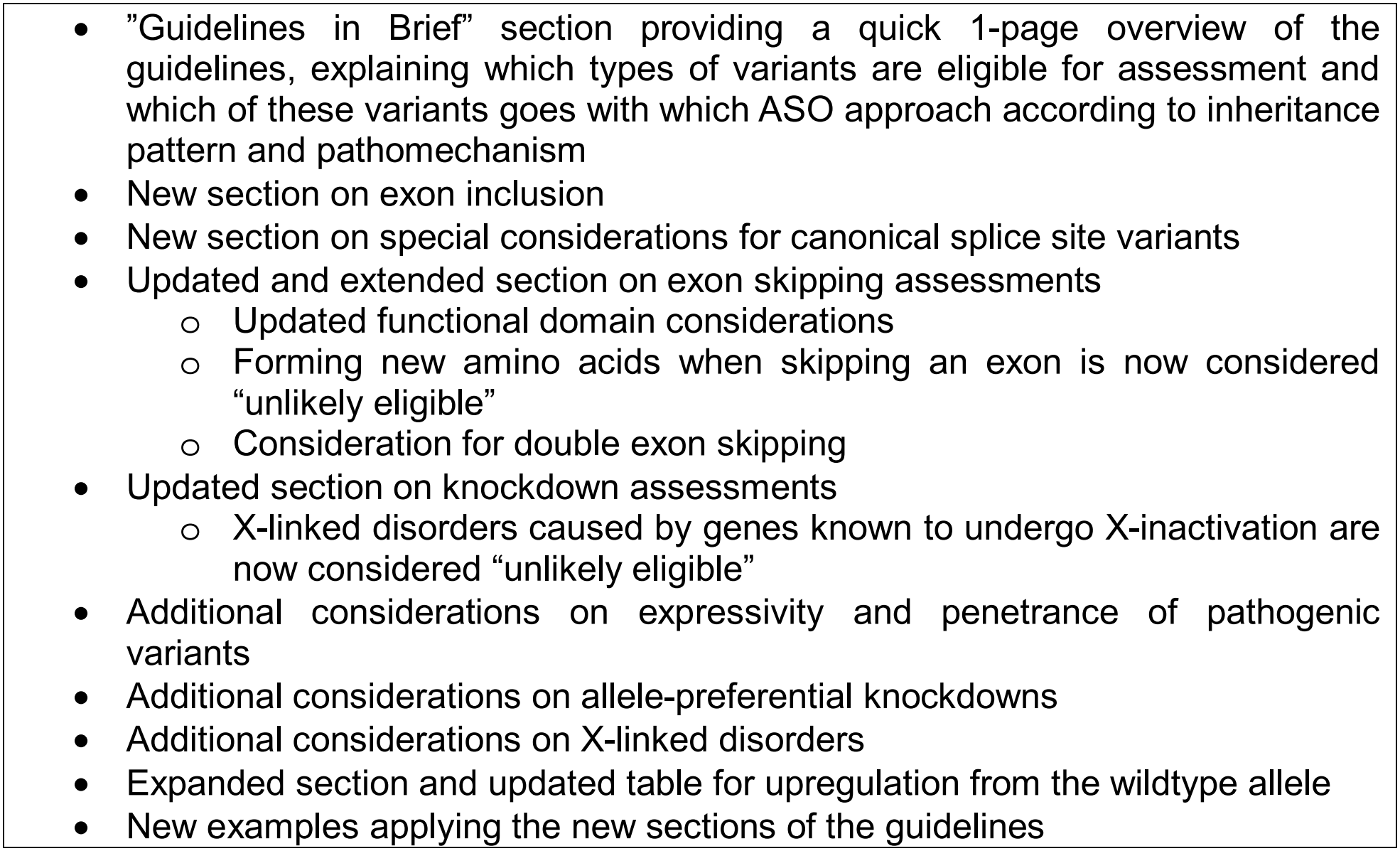
Overview of updates incorporated in v 2.0 of the N1C VARIANT guidelines.

|  |
|---|
| • ”Guidelines in Brief” section providing a quick 1-page overview of the guidelines, explaining which types of variants are eligible for assessment and which of these variants goes with which ASO approach according to inheritance pattern and pathomechanism<br>• New section on exon inclusion<br>• New section on special considerations for canonical splice site variants<br>• Updated and extended section on exon skipping assessments<br>o Updated functional domain considerations<br>o Forming new amino acids when skipping an exon is now considered “unlikely eligible”<br>o Consideration for double exon skipping<br>• Updated section on knockdown assessments<br>o X-linked disorders caused by genes known to undergo X-inactivation are now considered “unlikely eligible”<br>• Additional considerations on expressivity and penetrance of pathogenic variants<br>• Additional considerations on allele-preferential knockdowns<br>• Additional considerations on X-linked disorders<br>• Expanded section and updated table for upregulation from the wildtype allele<br>• New examples applying the new sections of the guidelines |

Version 2.0 further includes a new section on considerations for exon inclusion. Such approaches are potential strategies for variants impacting the canonical splice site and conserved splice region. While such a strategy was initially excluded in version 1.0, inclusion of this section aims to better reflect all potential ASO strategies, even when not broadly applicable, serving as a meaningful resource for the scientific community.

Version 2.0 also includes new considerations on penetrance and variable expressivity of variants and how this influences therapeutic decision-making, as well as more elaborate considerations for dosage sensitivity, explicitly on the use of allele-preferential approaches. Moreover, we extended discussions on different inheritance patterns, including a separate section specifically on X-linked disorders.

To demonstrate the use of the new guidelines, we are providing the reader with a new set of examples utilizing version 2.0 of the guidelines and explicitly addressing how the new sections can be interpreted.

Lastly, we have added a “Guidelines in Brief” section to the new extensive guideline document that provides a very quick overview and guide for which types of variants could be assessed with these guidelines. With this, we are addressing the need for clinicians to have a short overview readily available to aid in prioritizing clinical cases for further assessment, as we recognize that the assessment required for each case using the guidelines is beyond what can be performed in a day-to-day clinical setting (supplementary file S1).

### AVEC usage and output

Manual assessment of pathogenic variants for ASO eligibility currently requires detailed knowledge of various bioinformatic data sources. To avoid having to manually retrieve all relevant information, we developed AVEC (avec.uni-koeln.de) with the aim of reducing manual errors and accelerating eligibility assessments. Taking a variant conforming to HGVS nomenclature as input,^52^ AVEC outputs information relevant for the eligibility assessment. AVEC will make its initial analysis based on the transcript given by the user but will allow the user to switch to the MANE Select transcript. With this flexibility, we allow users to input a transcript that might have more clinical importance in a specific tissue than the MANE Select transcript.

Following variant input, AVEC will provide an overview of relevant information on the variant including the Ensembl transcript ID, the corresponding Ensembl Gene ID, genomic coordinates of the variant, ClinGen mode of inheritance and dosage sensitivity predictions.^28^ AVEC further provides a visualisation of the variant location within the transcript and, where applicable, protein domain information (Figure 1).

**Figure 1.**
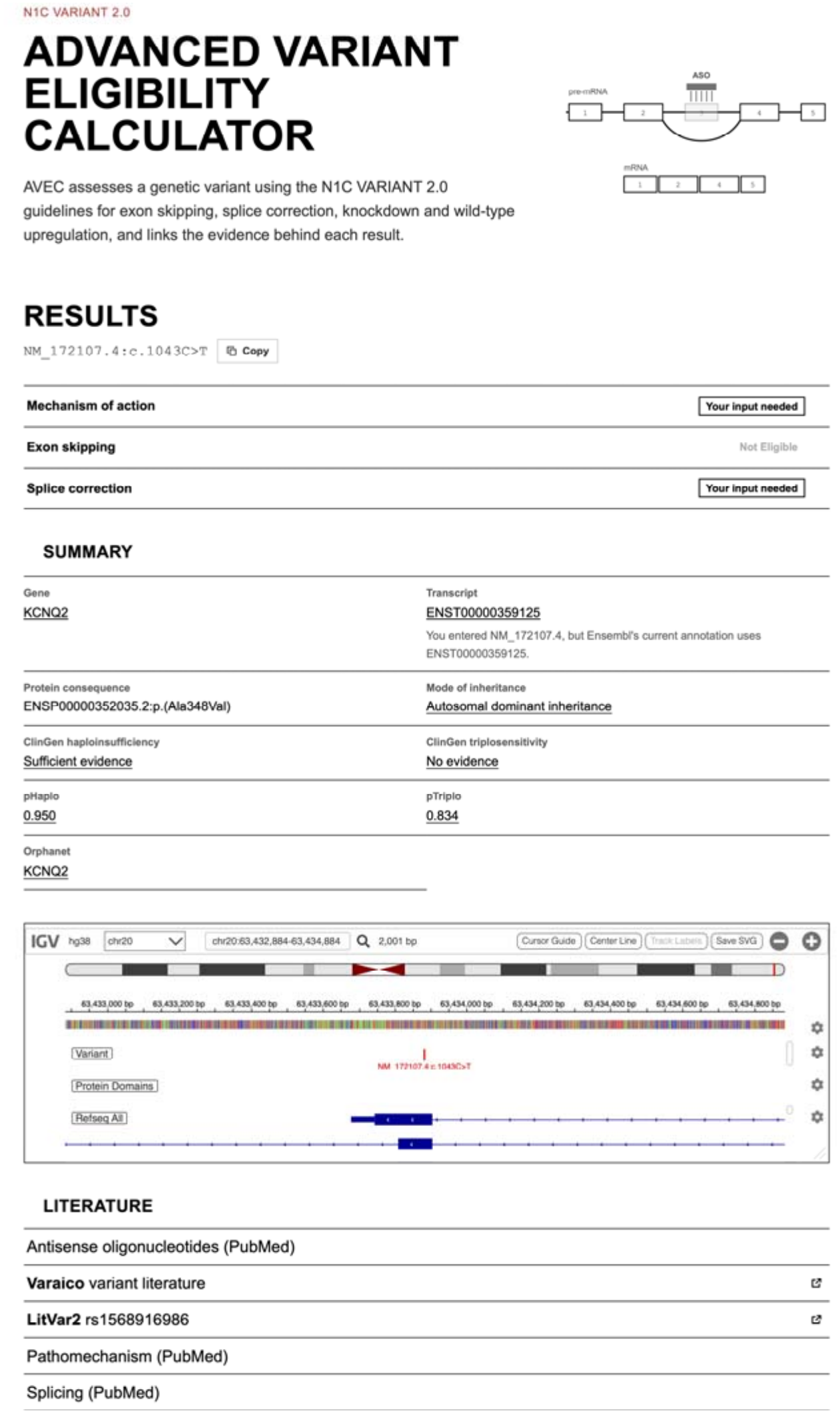
AVEC example output. Displayed is the output for variant NM_172107.4:c.1043C>T in the KCNQ2 gene. AVEC provides an overview of the assessment results, a summary with general information on gene, transcript, mode of inheritance, dosage sensitivity as well as a visual representation of the variant within the transcript. AVEC further provides an automated literature search querying specific search terms and databases.

AVEC provides pre-determined literature queries allowing the user to identify relevant literature on the pathomechanism, splice-altering effects, and potential therapies using the integrated PubMed queries. AVEC also provides a link to Varaico and LitVar2.

AVEC then provides an overview of therapeutic assessments. By default, each exonic variant is assessed for exon skipping (Figure 2). The user is tasked with providing the inheritance pattern and pathomechanism, which will allow for assessment of knockdown approaches and upregulation from the wildtype allele. It should be noted that the mode of inheritance given by AVEC in the overview section is derived from the ClinGen consortium and is gene– and not variant-specific. Special attention must be paid for genetic disorders with different modes of inheritance or pathomechanisms. The common pathomechanism and inheritance pattern for this gene might not be the variant-specific one; therefore, the variant-specific pathomechanism should be manually verified. The integrated literature search can help with that. If no such information is given, only exon skipping will be assessed (default assessment). Where applicable, AVEC will also provide information on therapies available in the N1C Gene Registry.

**Figure 2.**
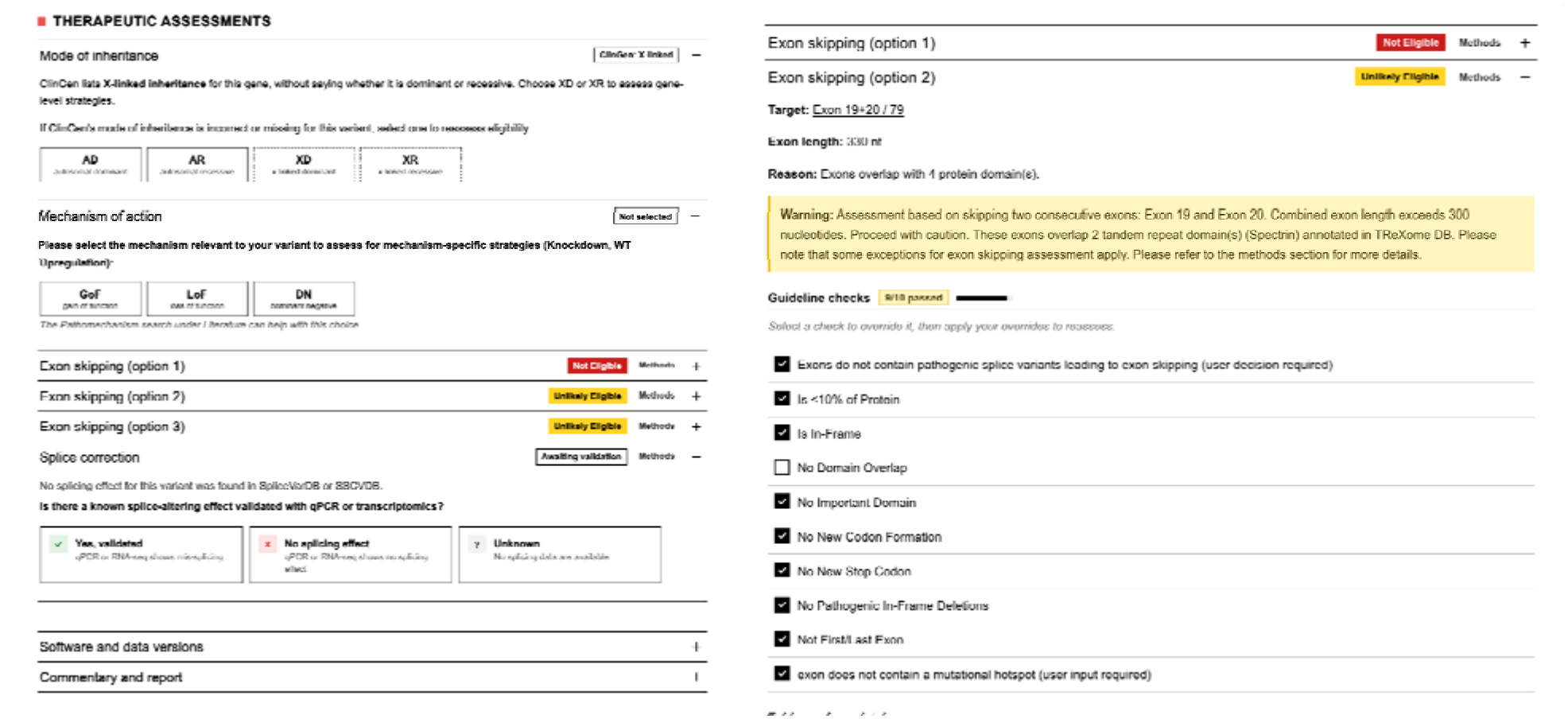
AVEC example output for variant assessment of NM_004006.3:c.2500del demonstrating exon skipping assessment (including double exon skipping) where no additional information has yet been provided. Left: Option 1 considers skipping of the target exon, whereas options 2 and 3 consider the adjacent upstream and downstream exons as double-exon skipping, respectively. Right: Specific exon skipping assessment using Option 2. Overrides can be made by selecting and unselecting the different criteria.

AVEC automatically applies the criteria of the VARIANT v2.0 guidelines and lists the information based on the criteria. For example, it lists the exon number within the transcript (in parentheses within the coding sequence), Ensembl Exon ID, the fraction of the protein coding sequence encoded by the exon, the number and type of domains within the exon, and the known pathogenic or likely pathogenic variants within and surrounding (canonical splice sites) the exon. AVEC further evaluates double exon skipping, taking the adjacent exons (upstream and downstream) into account. Based on this information, the tool outputs an initial eligibility category (Figure 2).

The user can then adjust the assessments and accept or reject specific criteria and use the “commit override” button to apply these to the exon skipping assessment (Figure 2).

For knockdown and wildtype upregulation assessments, the user provides additional information like pathomechanism and inheritance pattern (Figure 2). The user can use the integrated literature search to obtain this information. Once this information is provided, AVEC automatically applies the criteria of the VARIANT v2.0 guidelines. For upregulation approaches, AVEC will solely provide information on possibly identified options that the assessor is required to verify themselves.

For splice correction approaches, AVEC retrieves relevant data from SpliceVarDB and SSCVDB^37,38^ or accepts assessor-supplied evidence when database information is unavailable. It applies positional criteria from the N1C VARIANT guidelines, with manual review required when functional data support a different interpretation. For example, variants within –6 and –100 bp or +6 and +50 bp of the canonical splice sites that do not lead to branch-point weakening may be falsely classified as ‘unlikely eligible’ or ‘not eligible’ and should be manually overridden if the user has evidence of no branch-point weakening. The user is also asked to decide whether there are expected pathogenic effects independent of splicing. That is, for example, splice-altering exonic variants that may lead to an altered function of the protein independent of splicing, like a nonsense pathogenic variant. AVEC will categorize eligibility according to the guidelines (supplementary file S1) and give an explanation of why a category is chosen (eligible, likely eligible, unlikely eligible, not eligible, unable to assess). Additionally, AVEC provides links to the underlying databases used to make these decisions to increase transparency and aid in manual verification of the results.

### Validation of AVEC output on a manually assessed variant cohort

A set of previously manually assessed variants for ASO eligibility were screened using AVEC.^21^ Of these 152 variants, 140 variants were in scope for assessment with AVEC. Initial concordance was observed in 95 of these cases (26 of which would be classified “unable to assess” for manual assessment, but had concordant exon skipping assessments with AVEC as AVEC assesses all variants for exon skipping). Of these 95, 90 were concordant for their exon skipping assessment, 3 for their knockdown assessment, and 2 for being classified as unable to assess. Concordance increased to 138/140 variants following incorporation of additional data into the AVEC assessment. Of the additional 43 cases made concordant following implementation of additional data, 13 were made concordant by indicating information pertaining to important domains or pathogenic in-frame deletions not picked up by the tool, 16 by indicating functional data availability and pathomechanism, 8 by indicating existence (or lack of) splicing data, and the remaining 6 through a mixture of additional data (mechanism, ASO availability, etc.). Of these 43 new concordant cases, 12 were concordant for their exon skipping assessment (9 of which should be classified as unable to assess for manual assessment, but are assessed by AVEC by default), 16 for their knockdown assessment, 4 for splicing, 7 for wildtype upregulation, and 4 for being classified as unable to assess. Therefore, AVEC was concordant in some aspects of the assessment for 138/140 (98.6%) of the assessed cases. The 2 remaining cases that were still not made concordant following data input were large single gene deletions, highlighting the need to manually assess these variants.

**Figure 3.**
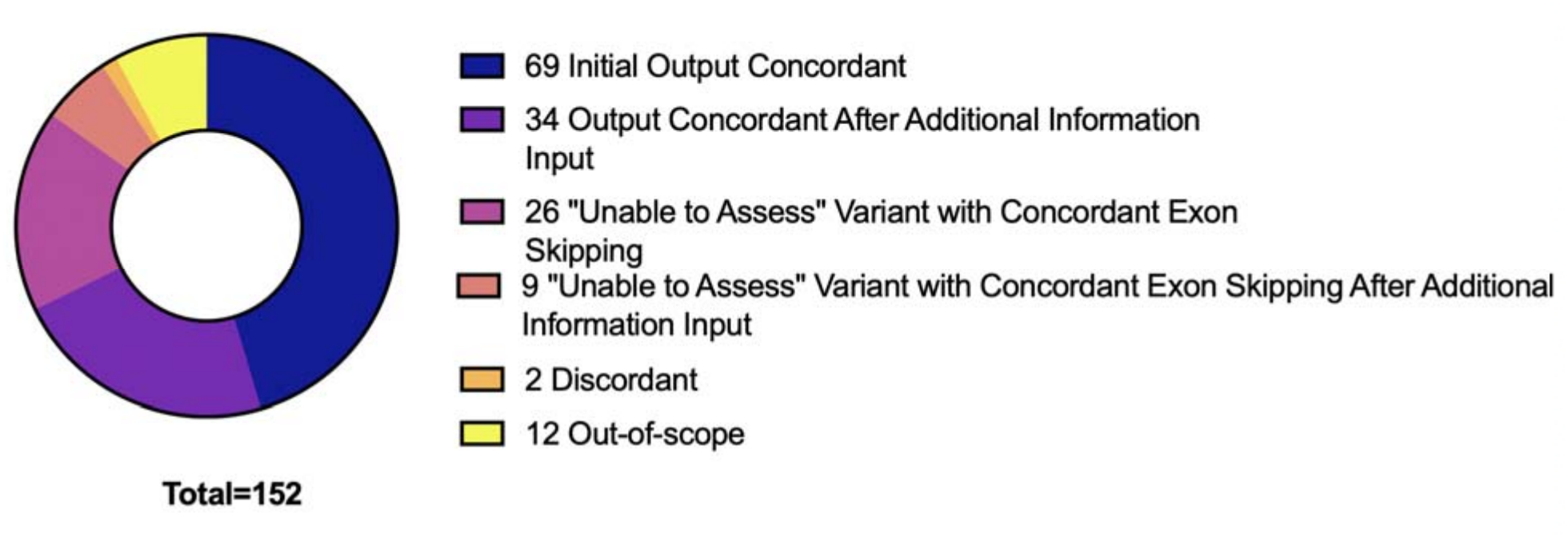
Comparison of AVEC variant assessment and previously manually assessed variants. Exon skipping only represents variants where exon skipping assessment is in accordance with the guidelines, but the variant pathomechanism is unknown and variant therefore is ‘unable to assess’.

## Discussion

As we strive to move beyond these diagnoses of rare genetic diseases to treating individuals using a variety of therapeutic modalities targeted at the genetic cause of disease, it becomes increasingly important to provide timely and accurate assessments of the eligibility of genetic variants for therapeutic intervention.

Following the release of the first consensus guidelines assessing pathogenic DNA variants for ASO eligibility,^19^ the N1C PIWG has now updated their guidelines with a version 2.0. The outcome is a refined version of consensus guideline expanding the types of variants evaluated and exploring special considerations and exceptions in more detail. To ensure the guidelines maintain utility in a day-to-day clinical setting and can provide the much-needed support to clinicians to assess their patient cases, we are now supplementing the guidelines with a “Guidelines in Brief” to help with initial prioritisation. The PIWG will continue reviewing these guidelines annually to iteratively improve usability and incorporate new knowledge.

To address the need for rapid assessments, reducing the amount of time spent collecting information relevant to assessment, and reducing errors made in this process, we have developed AVEC. By semi-automating the assessment process, it helps users to identify ASO strategies for specific variants.

AVEC is designed to support, rather than replace, expert assessment, and user input is an integral component of its workflow. Nevertheless, incomplete or incorrect user inputs can affect assessment outcomes. The tool also depends on the quality and completeness of publicly available databases. Despite advances in protein annotation,^53,54^ functional domain annotations may be inaccurate or incomplete. AVEC’s domain annotations should therefore prompt manual review rather than be interpreted as definitive evidence of the functional consequences of exon skipping. Similarly, ClinVar classifications reflect submitted interpretations and may be inaccurate.^55^ To address these gaps or discrepancies, AVEC allows users to incorporate additional evidence including findings from variant-specific functional studies, and override the individual assessment criteria. These adjustments support expert interpretation but do not eliminate uncertainty, and their rationale and supporting evidence should be documented.

The evaluation of AVEC also has limitations. The cohort comparison was based on a single retrospective dataset reassessed by one assessor, limiting generalizability and precluding assessment of inter-assessor reproducibility within that analysis. Furthermore, the reported concordance includes partial, strategy-specific agreement, including exon-skipping assessments for variants whose overall eligibility remained unresolved, and should not be interpreted as exact agreement across all therapeutic strategies. Agreement after additional evidence and manual input reflects the performance of an expert-assisted workflow rather than that of the tool alone. Finally, this study did not evaluate clinical outcomes; agreement with manual assessments does not establish therapeutic efficacy, safety, or patient-level suitability for treatment. Prospective evaluation in independent cohorts, using predefined strategy-specific endpoints and clearly documented assessment procedures, is needed to establish reproducibility and clinical utility.

We generally recommend supplementing tool usage with checking the relevant section in the VARIANT guidelines. Similar to tools like Varsome^37^ and Franklin,^56,57^ aiding in pathogenicity assessments of DNA variants, we view AVEC as a helper in the assessment, not a replacement for the individual performing the assessment. Thus, a certain level of training and experience is necessary before AVEC can be used optimally, as is the case for any (semi-)automated assistance in human disease evaluation. This tool, much like any other screening tool, should only be used carefully on the background of genetic and clinical specialist knowledge.

The N1C PIWG has established a task force of trained assessors to systematically evaluate variants using the N1C VARIANT guidelines. The assessments are regularly updated in the N1C Gene Registry and are also available through DECIPHER.^58^ The registry serves as a data source for AVEC, allowing the tool to draw on a growing body of curated assessments. We plan to incorporate evidence from new studies and update AVEC alongside revisions to the N1C VARIANT Guidelines over time.

A complete assessment of an individual’s therapeutic eligibility should extend beyond ASOs to modalities such as gene replacement and gene editing. An AVEC classification of “not eligible” applies to the specific ASO strategy assessed and does not preclude evaluation of alternative approaches. Modality selection should consider tissue delivery, expected benefit and durability, safety and treatment burden, alongside development and manufacturing timelines, regulatory requirements, costs, and access. These factors should be weighed against disease progression, the therapeutic window, and patient and family preferences. N1C is developing complementary guidelines for assessing variant eligibility for gene replacement and gene editing strategies.

Regardless of modality, molecular eligibility alone does not establish clinical suitability for treatment. Variant-level assessment must therefore be complemented by evaluation of the gene, disease, and individual’s clinical presentation. The N1C consensus framework for assessing genes and hereditary diseases provides guidance on the gene– and disease-level components of this evaluation.^59^ The 1 Mutation 1 Medicine (1M1M) consortium has likewise developed and applied a framework integrating variant-, disease-, and patient-level considerations. ^60^ Similarly, the UK Platform for Nucleic Acid Therapeutics (UPNAT) framework combines disease, functional-model, and patient assessments with the N1C VARIANT assessments.^61^

Together, the N1C VARIANT 2.0 guidelines and the freely accessible AVEC tool provide updated guidance and a transparent, expert-assisted workflow for assessing molecular eligibility for ASO development. Prospective studies are needed to evaluate AVEC’s impact on assessment time and inter-assessor consistency and to establish its clinical utility.

## Conflicts of interests

The authors do not declare a conflict of interest regarding this work. Several authors are volunteers, working group and/or scientific advisory board members of the N=1 Collaborative.

## Supporting information

Supplementary file S1: N1C-VARIANT Guidelines 2.0

Supplementary file S2: Updated Table for Wildtype upregulation

Supplementary file S3: Literature search terms

Supplementary file S4: Manual and AVEC variant assessments

## Data Availability

All data produced in the present study are available upon reasonable request to the authors

https://avec.uni-koeln.de/

https://github.com/emilschober/AVEC

## Acknowledgments

We would like to thank all colleagues and N1C members that have used the N1C guidelines in the past year and have provided us with feedback and suggestions for improvement. The authors stress that any use of AVEC should be guided by human geneticists and clinical specialists and is not a substitute for specialist evaluation by dedicated physicians.

## Use of Generative AI

During the preparation of this work, the authors used Claude Code 2.1.215 to assist in AVEC development. After using this tool, the authors reviewed and edited the content as needed and take full responsibility for the content of the publication.

## Author contributions

D.C., M.C.L., L.N., E.S., A.S. conceptualized and drafted the initial version of the v2.0 N1C VARIANT guidelines, which was later reviewed and edited by E.S., K.C., D.L.C., N. E., C. K., J.M., H.J.S., N.L., E.B.W., E.W., L.B., A.A.R., D.B., A.M.D., M.S., H.Z., G.C., and H.S.D.. B.H. generated the WT upregulation overview table. E.N.S. developed and built AVEC. D.C., H.S.D., and M.C.L. tested AVEC and improved AVEC functionality. E.N.S., D.C., H.S.D., and M.C.L. drafted the manuscript. D.C. and M.C.L. provided the test variants and D.C., H.S.D., and E.N.S. conducted the assessment rounds. D.C. reassessed the previously published variants using AVEC. K.C., D.L.C., N.E., C.K., N.L., J.M., L.N., H.J.S., E.B.W., and E.W. were part of the experienced assessor feedback group, L.D., J.K., S.K., P.L., R.L., H.L., R.M., V.S., C.S., S.W., and L.W. were part of the novice assessor feedback group. L.N. made the video tutorial. All authors reviewed the manuscript. Assessors were named in alphabetical order. E.N.S. and D.C. are shared first authors. H.S.D. and M.C.L. supervised the project and are shared senior and corresponding authors.

## Funding

M.C.L. was funded by a Walter Benjamin Fellowship of the German Research Foundation (Deutsche Forschungsgemeinschaft [DFG], project no. 521414448) and a Sectorplannen position from the Dutch government. M.C.L. is currently funded by the Department of Paediatrics at the University of Oxford. This work was supported by the MRC Centre of Research Excellence in Therapeutic Genomics (MR/Z504725/1).

D.C. and other Toronto authors acknowledge funding from the Azrieli Precision Child Health Platform and the SickKids Foundation.

E.N.S. is funded by a Studiumsstipendium of the Friedrich-Ebert Stiftung. E.N.S. was supported by the Koeln Fortune Program/ Faculty of Medicine, University of Cologne.

E.B.W. is supported by Wellcome Trust Doctorate Award 495 (218486/Z/19/Z).

A.M.D. was supported by the Boston Children’s Hospital Translational Research Program and a Thrasher Research Fund Early Career Award.

M.A.C. received support from the Mayo Clinic Center for Individualized Medicine and Kevin Merszei Career Development Award.

This work was co-funded by the European Union under the Horizon Europe programme (Grant Agreement No 101156595 — ERDERA) (to M.S.). Views and opinions expressed are, however, those of the author(s) only and do not necessarily reflect those of the European Union or the granting authority.

## Web resources

AVEC can be accessed here: https://avec.uni-koeln.de

A video tutorial explaining how to use AVEC can be accessed here: https://youtu.be/wMxbdUAIv9k

## Data and code availability

The code generated during this study is available under the following github-repository: https://github.com/emilschober/AVEC

## Supplementary materials

Supplementary file S1: N1C-VARIANT Guidelines 2.0

Supplementary file S2: Updated Table for Wildtype upregulation

Supplementary file S3: Literature search terms

Supplementary file S4: Manual and AVEC variant assessments

## Notes

### Competing Interest Statement

The authors have declared no competing interest.

